# Uncertainty-Aware and Localization-Guided Deep Learning for Smartphone-Based Oral Cancer Screening

**DOI:** 10.64898/2026.12.20.26370950

**Authors:** S Farzana, Keerthana Patnaik, Praveen Birur, Anupama Shetty, Chinnababu Sunkavalli, PK Vinod

## Abstract

**Background:** Artificial intelligence (AI)-based analysis of smartphone photographs offers an opportunity to support frontline health workers in screening for oral potentially malignant disorders (OPMDs) in communities without specialist access. However, reliable screening requires not only accurate classification but also the ability to identify predictions that may be incorrect and warrant specialist review.

**Objective:** This study aimed to evaluate whether uncertainty quantification methods and lesion localization supervision can make a compact deep learning model for smartphone-based oral cancer screening more reliable.

**Methods:** We trained an EfficientNet-B2 classifier on 3160 images from four screening cohorts and compared three uncertainty quantification methods (Monte Carlo dropout, deep ensembles, and heteroscedastic loss) for referring uncertain cases to a specialist. We further investigated whether incorporating a lesion localization head during training improves uncertainty estimates.

**Results:** All three methods achieved similar classification accuracy (81%–82%). Deep ensembles showed the best calibration and required the fewest referrals to achieve 90% accuracy among retained cases, whereas the heteroscedastic model produced the most high-confidence errors. Localization supervision maintained comparable classification accuracy while reducing expected calibration error, improving the AUROC for detecting misclassifications, and reducing high-confidence errors. However, in the least-represented cohort, uncertainty estimates from none of the methods identified errors better than chance.

**Conclusions:** These findings demonstrate the potential of uncertainty quantification and lesion localization supervision to improve the reliability of AI-assisted oral screening, while highlighting the need for site-specific validation of referral thresholds.

## 1 Introduction

Oral cancer is a major cause of cancer-related death in India and other low- and middle-income countries. Most oral cancers are preceded by oral potentially malignant disorders (OPMDs), such as leukoplakia, erythroplakia, and oral submucous fibrosis, which are visible on clinical examination [1]. Identifying these lesions allows patients to be referred for biopsy and treatment before malignant transformation. In many of these countries, however, the specialists who perform oral examinations work mainly in urban hospitals, and population screening depends on frontline health workers with limited training in oral medicine.

Smartphone photographs taken by frontline health workers offer one way to extend screening. A deep learning model trained on these images could give the health worker an assessment at the point of care and help decide whom to refer. A number of studies have investigated clinical photographs as inputs for deep learning models to detect premalignant and cancerous oral lesions [2–11], reporting promising diagnostic performance across a range of classification tasks and imaging settings. Our own studies using smartphone images from Indian community screening programs compared convolutional neural networks and vision transformer architectures for classifying oral cavity images as suspicious or non-suspicious. DenseNet-201 achieved performance comparable to the Swin Transformer, despite having less than one-quarter of its parameters, using images taken by trained health workers [12]. However, when evaluated on images collected by untrained frontline health workers, model performance declined, highlighting the challenges posed by variations in image quality and focus. Furthermore, Grad-CAM visualizations showed that the regions contributing to model predictions extended beyond the lesions, suggesting that region-level annotations could help guide the model towards more precise lesion localization [12]. Subsequent work explored the deployment of these models through smartphone-based native and web applications for community screening[13].

Together, these studies highlighted two practical considerations for community-based screening: the need for models that can accommodate variability in image acquisition and the importance of computational efficiency for deployment on smartphones, including offline use. However, conventional performance metrics such as accuracy, sensitivity, and specificity, used to evaluate these models, characterize performance across a test set but do not indicate how reliable a prediction is for an individual image. This distinction is particularly important in screening. For example, a model may assign high confidence to an incorrect prediction when presented with a blurred image or an unusual lesion presentation, without giving the health worker any indication that the prediction warrants further review. A missed lesion could delay diagnosis, whereas a false positive could lead to an unnecessary referral. Research in this area has called for exploration of uncertainty quantification (UQ) techniques that may support the clinical deployment of AI-assisted oral cancer screening [11,14].

Uncertainty quantification addresses this limitation by providing an estimate of confidence for each prediction [15]. If the estimates are informative, the system can act on confident predictions and refer uncertain ones to a specialist, an approach known as selective classification. In oral cancer screening, Song et al. [16] demonstrated that referring uncertain cases using a Bayesian deep learning model improved accuracy among the cases retained. Similarly, Lin et al. [17] showed that excluding high-uncertainty predictions from an oral cancer classifier substantially improved performance on out-of-distribution images, further supporting the value of uncertainty-based referral in this setting. Several UQ methods are commonly used, including Monte Carlo (MC) dropout [18], deep ensembles [19], and heteroscedastic models [20]. These methods capture different sources of uncertainty. Heteroscedastic models estimate input-dependent noise, referred to as aleatoric uncertainty, whereas MC dropout and deep ensembles can also capture epistemic uncertainty arising from limited training data. The latter is particularly relevant in screening settings, where models may encounter images that differ from those represented in their training data. The methods also differ in computational requirements, an important consideration for deployment on smartphones. Furthermore, the usefulness of predicted probabilities for referral decisions depends on calibration, which measures the agreement between predicted probabilities and observed outcome frequencies. Modern neural networks are often overconfident, making calibration an important aspect of reliable prediction [21]. A systematic comparison of these methods is needed to understand how their reliability varies across the diverse imaging conditions and health worker skill levels encountered in community-based oral cancer screening programs.

A related question is whether the model bases its predictions on the lesion itself. Classifiers trained using only image-level labels may learn features that correlate with the target label in the training data but are not directly related to the lesion, such as lighting, image framing, or the anatomical site photographed [22]. Consequently, a model may produce confident predictions based on irrelevant image features. An approach to address this is to provide additional supervision for lesion localization during training, encouraging the model to learn features associated with the relevant tissue. However, whether localization supervision improves the reliability of uncertainty estimates in oral cavity images remains unexplored.

In this study we use EfficientNet-B2 [23], which has fewer than half the parameters of DenseNet201, and evaluate it on 3160 images from four screening cohorts in India, including images from our earlier studies. We address two questions:

1. How do MC dropout, deep ensembles, and heteroscedastic loss compare in identifying where the model is actually uncertain, and in the accuracy attained by referring uncertain cases?
2. Does incorporating a bounding box regression head for lesion localization during training improve the model’s uncertainty estimates?

## 2 Methods

### 2.1 Data

The dataset comprised 3,160 oral cavity photographs collected from four sources in India (Table 1).

**Table 1.** Number of images by cohort, class, and split.

| Cohort | Class | Training | Validation | Test | Total |
|---|---|---|---|---|---|
| Talwar et al. [12] | Non-suspicious | 513 | 171 | 171 | 855 |
|  | Suspicious | 513 | 171 | 171 | 855 |
| Grace Camp | Non-suspicious | 250 | 83 | 85 | 418 |
|  | Suspicious | 250 | 83 | 85 | 418 |
| Desai et al. [13] | Non-suspicious | 117 | 39 | 39 | 195 |
|  | Suspicious | 117 | 39 | 39 | 195 |
| Vishnu Dental | Non-suspicious | 67 | 22 | 23 | 112 |
|  | Suspicious | 67 | 22 | 23 | 112 |
| Total |  | 1894 | 630 | 636 | 3160 |

- **Talwar et al**.: Images acquired by trained frontline health workers as part of the Biocon Foundation’s community oral cancer screening programme [12].
- **Desai et al**.: Images acquired by untrained frontline health workers at Grace Cancer Foundation screening sites [13].
- **Grace Camp:** Additional images collected at Grace Cancer Foundation screening camps that were not included in the earlier studies.
- **Vishnu Dental:** Images from screening camps conducted by Vishnu Dental College, Andhra Pradesh

Each image was labeled as suspicious or non-suspicious. The suspicious class contains OPMDs according to standard clinical criteria [1] and oral cancers; the non-suspicious class contains normal mucosa, normal variants, and benign conditions. For each suspicious image, a medical professional drew a box around the lesion.

To construct a balanced dataset, we included all suspicious images with available lesion annotations from each cohort and randomly sampled an equal number of non-suspicious images from the same cohort. Within each cohort, images from both classes were randomly divided into training (60%), validation (20%), and test (20%) sets, maintaining class and cohort representation across the splits. All performance evaluations were conducted on the held-out test set of 636 images.

### 2.2 Classification Model

All models share an EfficientNet-B2 backbone [23] pretrained on ImageNet. Its feature extractor has about 7.7 million parameters, compared with about 20 million for DenseNet201 [12]. Images are resized to 288 × 288 pixels. In the baseline classifier (Figure 1a), the backbone’s feature map is average pooled and passed through dropout (*p* = 0.5), a linear layer, and a sigmoid function, which gives the predicted probability 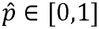 that the image is suspicious. The predicted label is suspicious when 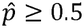.

**Figure 1.**
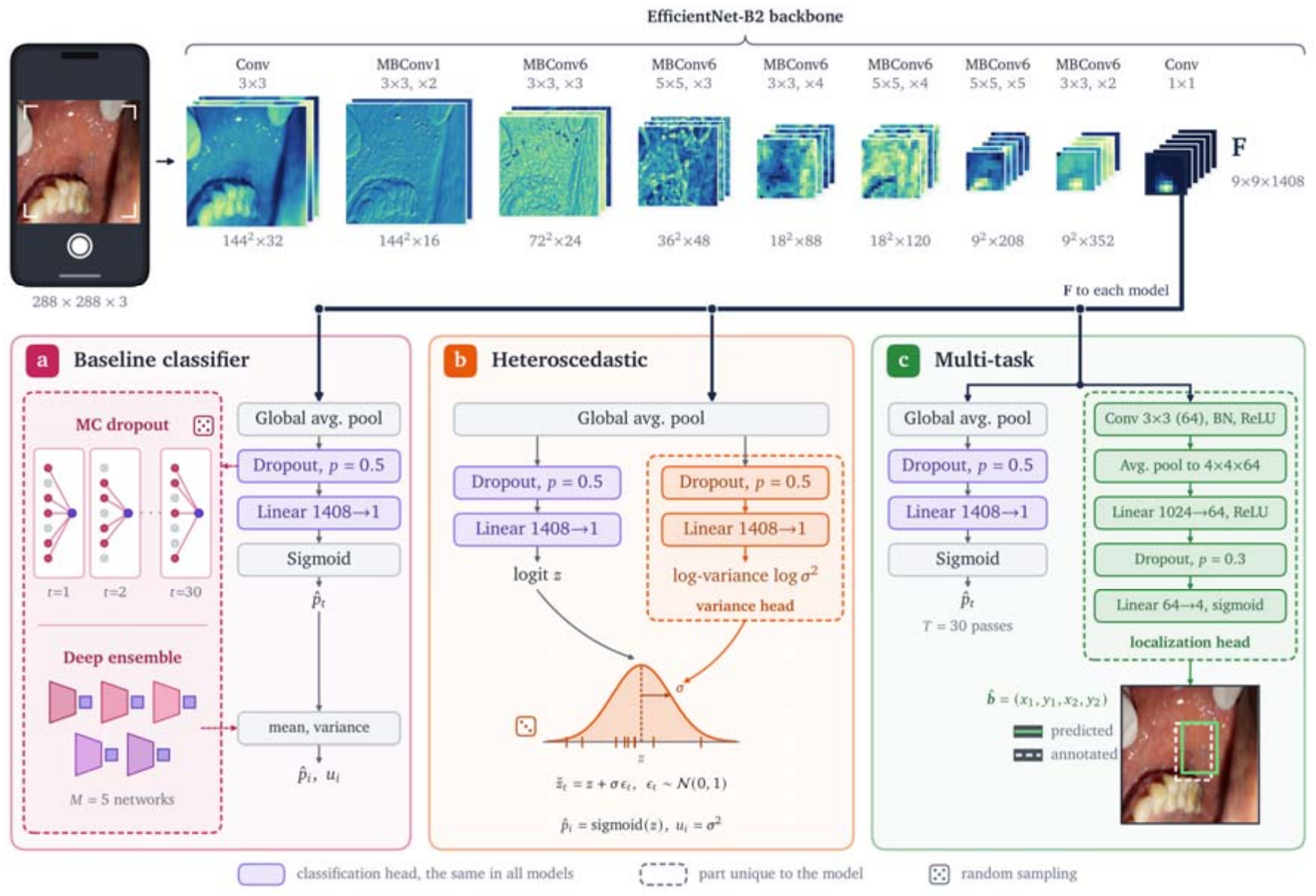
Model architectures. All models use the same EfficientNet-B2 backbone architecture, which maps a 288 × 288 photograph to a 9 × 9 × 1408 feature map ***F***. Each model was trained separately and has its own weights. Purple blocks form the classification head, which is the same in all models, and dashed outlines mark the parts specific to each model. (a) Baseline classifier, used for MC dropout and as each member of the deep ensemble. (b) Heteroscedastic model, whose second head predicts the variance of the logit. (c) Multi-task model, whose localization head regresses the lesion box from ***F*** before pooling. The image in (c) shows the model’s predicted box (green) and the annotated box (white) for the test image.

### 2.3 Uncertainty Quantification Methods

We compared three methods. Each produces a predicted probability 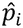 and an uncertainty score *u*_*i*_ for each test image *i*.

#### MC dropout

Dropout in the classification head is kept active at test time, and the network is run *T* = 30 times on each image [18]. The prediction 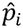 is the mean of the *T* probabilities, and *u*_*i*_ is their variance. Because dropout is applied only after the backbone, the backbone features can be computed once per image and only the final layer needs to be repeated.

#### Deep ensembles

Five copies of the baseline classifier are trained independently with different random seeds, which change the initialization of the classification head, the dropout masks, and the order of training batches [19]. At test time each member gives one deterministic probability. The prediction 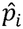 is their mean, and *u*_*i*_ is their variance.

#### Heteroscedastic loss

A second head is added after the pooled features to predict the log-variance log *σ*^2^(*x*) of the logit (Figure 1b) [20]. During training, 20 perturbed logits 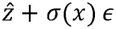, with *ϵ* ~ *N*(0, 1), are sampled for each image, and the loss is the binary cross-entropy averaged over the samples. At test time a single forward pass gives 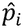 from the logit and *u*_*i*_ = *σ*^2^(*x*_*i*_).

### 2.4 Localization-Guided Multi-Task Model

A localization head is added to the baseline classifier (Figure 1c), with the classification head remaining unchanged. The localization head takes the backbone’s feature map before pooling, applies a 3 × 3 convolution with batch normalization and ReLU, pools the result to a 4 × 4 grid, and passes it through two linear layers to predict the four corners of the lesion box, normalized to [0, 1]. The training loss is given by:

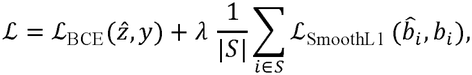

where 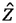 is the classification logit, *y* ∈ {0, 1} is the label, *S* is the set of suspicious images in the mini-batch, and 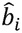 and *b*_*i*_ are the predicted and annotated boxes. Non-suspicious images contribute only to the classification term. At test time, 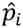 and *u*_*i*_ are computed from *T* = 30 dropout passes of the classification head, as for MC dropout.

### 2.5 Training

All models were trained with the Adam optimizer, a learning rate of 10^−4^, and a mini-batch size of 32 on NVIDIA A100 GPUs. Training images were augmented with random horizontal and vertical flips and color jitter in brightness, contrast, and saturation. All models were trained for up to 50 epochs, with early stopping on validation loss.

### 2.6 Evaluation

#### Classification

We report accuracy, sensitivity (the proportion of suspicious images classified as suspicious), specificity (the proportion of non-suspicious images classified as non-suspicious), and the area under the ROC curve (ROC-AUC).

#### Calibration

A model is calibrated if its predicted probabilities match observed frequencies; for example, about 80% of images with 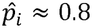 should be suspicious. We divide [0, 1] into *M* = 10 equal-width bins *B*_1_, …, *B*_*M*_, assign each image to the bin containing 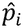, and compute the expected calibration error [21] as the weighted average difference between the mean predicted probability and the proportion of suspicious images in each bin:

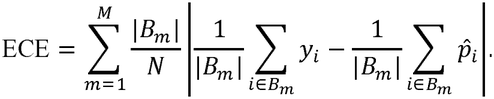

Lower values indicate better calibration.

#### Error detection

For referral to be useful, the model should be more uncertain about the images it misclassifies. Let *e*_*i*_ = 1 if image *i* is misclassified and 0 otherwise. AUROC-UQ is the area under the ROC curve when *u*_*i*_ is used to predict *e*_*i*_, which equals the probability that a randomly chosen misclassified image has a higher uncertainty score than a randomly chosen correctly classified one:

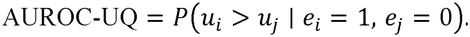

A value of 0.5 means that the uncertainty score carries no information about errors, and 1.0 means that every error is more uncertain than every correct prediction. AUROC-UQ does not depend on a referral threshold.

#### Referral

In selective classification, test images are ranked by *u*_*i*_, and those above an uncertainty threshold are referred to a specialist while the model classifies the rest. We report the percentage of images retained (coverage) and the accuracy on retained and referred images at three operating points: the threshold at which retained accuracy reaches 90%, and fixed referral of the 10% and 20% most uncertain images.

### 2.7 Ethical Considerations

This study was a secondary analysis of oral cavity photographs collected during community oral cancer screening programs. The data collection was approved by the Ikon Independent Ethics Committee (SBS-2020-2) and the Institutional Ethics Committee of KLE Society’s Institute of Dental Sciences, Bengaluru (KIDS/IEC/02-2021/06). Informed consent was obtained from all participants.

## 3 Results

We first compare the three uncertainty methods (Sections 3.1–3.3), then examine the effect of localization supervision (Section 3.4), and finally compare all four models across cohorts (Section 3.5).

### 3.1 Classification and Calibration of the Uncertainty Methods

The three methods classified the test images with similar accuracy, sensitivity, and specificity, and their confidence intervals overlap (Table 2). Differences between methods were tested with a paired bootstrap, in which both methods are evaluated on the same resampled images, and are called significant when the 95% CI of the difference excludes zero.

**Table 2.** Comparison of the uncertainty methods on the test set. 95% CIs are shown below each estimate.

| Metric | MC Dropout | Deep Ensembles | Heteroscedastic |
|---|---|---|---|
| Accuracy (%) | 80.97<br>[77.83, 84.28] | 82.23<br>[79.25, 85.22] | 81.45<br>[78.30, 84.43] |
| Sensitivity (%) | 82.24<br>[78.06, 86.38] | 85.67<br>[81.63, 89.36] | 81.62<br>[77.43, 85.85] |
| Specificity (%) | 79.68<br>[75.08, 84.16] | 78.73<br>[73.74, 83.44] | 81.27<br>[76.87, 85.54] |
| ROC-AUC | 0.8858<br>[0.8600, 0.9098] | 0.9077<br>[0.8831, 0.9287] | 0.9018<br>[0.8776, 0.9237] |
| ECE ↓ | 0.0981<br>[0.0764, 0.1299] | 0.0748<br>[0.0535, 0.1043] | 0.1298<br>[0.1069, 0.1614] |
| AUROC-UQ ↑ | 0.7496<br>[0.7034, 0.7907] | 0.7641<br>[0.7186, 0.8082] | 0.7384<br>[0.6920, 0.7822] |

Deep ensembles had the lowest ECE, significantly lower than both single-network methods, and the heteroscedastic model had the highest, significantly higher than MC dropout. The heteroscedastic model therefore ranked images about as well as the ensemble, but its probabilities were further from the observed proportion of suspicious lesions.

For all three methods, misclassified images had higher uncertainty than correctly classified images more often than not, so the uncertainty scores contain information about errors. None of the differences in AUROC-UQ was significant, so on this test set the three methods could not be distinguished by how well their uncertainty ranks their errors.

### 3.2 Referral of Uncertain Cases

In a screening workflow, the model classifies the cases it is confident about and refers the rest. Table 3 shows coverage and accuracy at three operating points, and Figure 2 shows the risk-coverage curves of each model.

**Figure 2.**
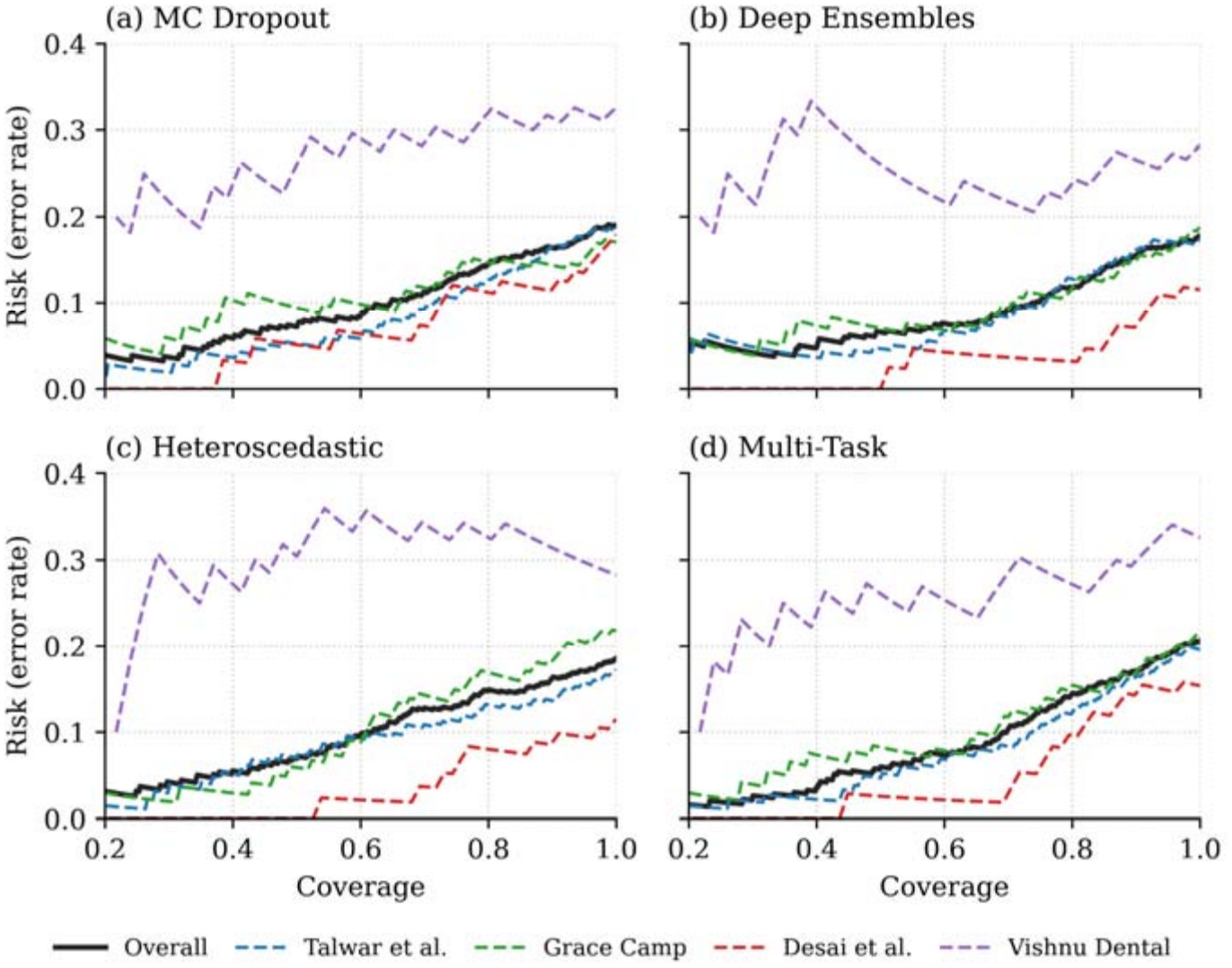
Risk-coverage curves on the test set, overall and by cohort.

**Table 3.**
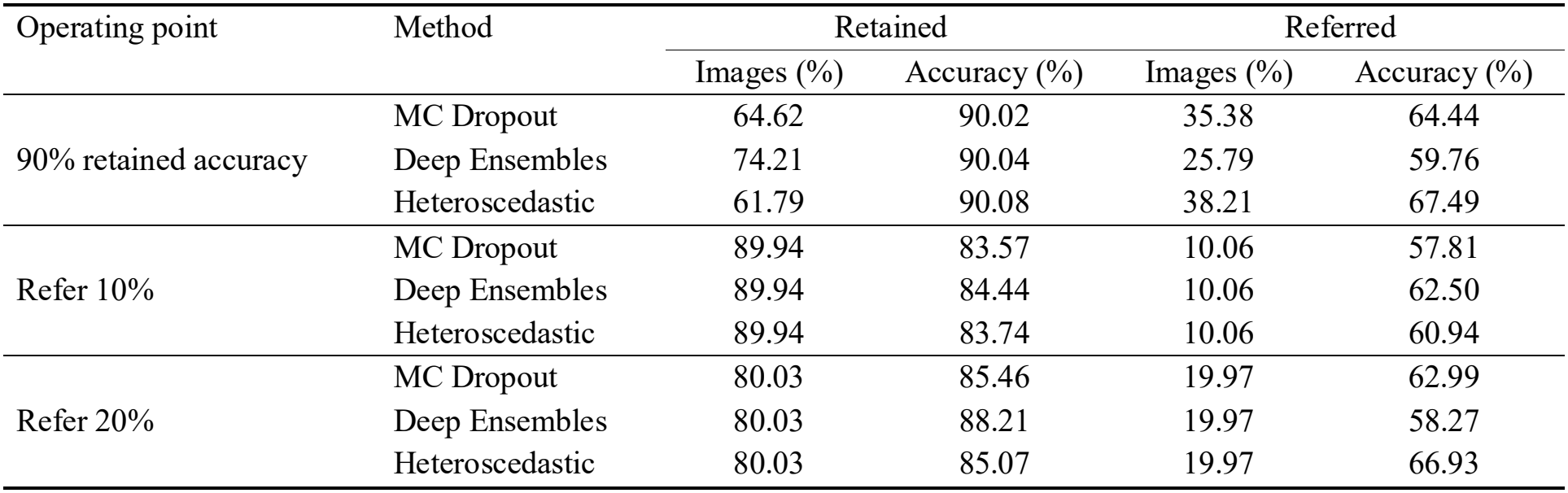
Referral of the most uncertain test images by the three uncertainty methods.

| Operating point | Method | Retained |  | Referred |  |
|  |  | Images (%) | Accuracy (%) | Images (%) | Accuracy (%) |
|---|---|---|---|---|---|
| 90% retained accuracy | MC Dropout | 64.62 | 90.02 | 35.38 | 64.44 |
|  | Deep Ensembles | 74.21 | 90.04 | 25.79 | 59.76 |
|  | Heteroscedastic | 61.79 | 90.08 | 38.21 | 67.49 |
| Refer 10% | MC Dropout | 89.94 | 83.57 | 10.06 | 57.81 |
|  | Deep Ensembles | 89.94 | 84.44 | 10.06 | 62.50 |
|  | Heteroscedastic | 89.94 | 83.74 | 10.06 | 60.94 |
| Refer 20% | MC Dropout | 80.03 | 85.46 | 19.97 | 62.99 |
|  | Deep Ensembles | 80.03 | 88.21 | 19.97 | 58.27 |
|  | Heteroscedastic | 80.03 | 85.07 | 19.97 | 66.93 |

To reach 90% accuracy on the retained cases, deep ensembles had to refer about a quarter of the test set, whereas MC dropout and the heteroscedastic model each had to refer more than a third. With a fixed budget of 20% referrals, the ensemble’s retained accuracy was significantly higher than that of the other two methods. With a budget of 10%, the differences were small and not significant. The overall curves in Figure 2a–c show the same ordering: for all three methods the error rate falls as more uncertain cases are referred, and the ensemble’s curve lies below those of the single-network methods over most of the range.

Accuracy on the referred cases shows how well each method selects its own errors. If the referral rule were perfect, every referred case would be one that the model had misclassified, and accuracy on referred cases would be zero. For all three methods, referred cases were classified correctly much less often than retained ones. The operating points shown in (Table 3) were chosen on the test set and illustrate the possible trade-offs. In practice, the threshold would be set on validation data and checked on newly collected images.

### 3.3 Error Composition

In screening the two types of error have different costs: a false positive leads to an unnecessary specialist visit, whereas a false negative can delay the diagnosis of a potentially malignant lesion. Table 4 lists the errors of each method by type and confidence.

**Table 4.** Errors on the test set (321 suspicious and 315 non-suspicious images). Confident errors are false negatives with 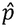 < 0.1 and false positives with 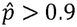. The last column gives the number of false negatives at the 20% referral operating point.

| Method | TP | FN | FP | TN | Confident FN | Confident FP | FN referred |
|---|---|---|---|---|---|---|---|
| MC Dropout | 264 | 57 | 64 | 251 | 19 | 23 | 25 / 57 |
| Deep Ensembles | 275 | 46 | 67 | 248 | 8 | 20 | 23 / 46 |
| Heteroscedastic | 262 | 59 | 59 | 256 | 34 | 31 | 17 / 59 |

All three methods divided their errors roughly evenly between false negatives and false positives, so none was biased toward either class at the default threshold. Deep ensembles had the fewest false negatives, which accounts for their higher sensitivity.

The methods differed more in how many errors they made with high confidence. The heteroscedastic model made significantly more confident errors than both other methods, and more than half of its missed lesions were assigned a probability below 0.1. Deep ensembles made significantly fewer confident errors than MC dropout. Confident errors matter because an uncertainty-based referral rule is unlikely to catch them.

### 3.4 Effect of Localization Supervision

Table 5 compares two models with and without localization guidance. Both compute uncertainty from 30 dropout passes of the classification head.

**Table 5.** Effect of localization supervision on the test set.

| Metric | Without localization | With localization |
|---|---|---|
| Accuracy (%) | 80.97 | 79.40 |
| Sensitivity (%) | 82.24 | 81.62 |
| Specificity (%) | 79.68 | 77.14 |
| ROC-AUC | 0.8858 | 0.8959 |
| ECE ↓ | 0.0981 | 0.0589 |
| AUROC-UQ ↑ | 0.7496 | 0.8009 |
| False negatives | 57 | 59 |
| False positives | 64 | 72 |
| Confident errors | 42 | 12 |

Localization supervision did not change classification: none of the differences in accuracy, sensitivity, specificity, or ROC-AUC was significant. However, it did change the uncertainty estimates. The multi-task model had lower ECE and higher AUROC-UQ, and it made fewer than a third as many confident errors. It also made significantly fewer confident errors than deep ensembles and the heteroscedastic model, and its ECE and AUROC-UQ were significantly better than those of the heteroscedastic model. Compared with deep ensembles, its ECE and AUROC-UQ were not significantly different, while its accuracy and sensitivity were significantly lower.

For referral, the multi-task model’s slightly lower accuracy before referral and its better ranking of errors offset each other. At fixed referral budgets its retained accuracy was the same as that of MC dropout, and to reach 90% retained accuracy it referred about five fewer patients per hundred (Figure 2d). Its referred cases had the lowest accuracy of all four models at every operating point, around 50%, meaning that the referral rule selected a larger share of its errors. Under the 20% budget it referred 36 of its 59 missed lesions, more than any of the uncertainty methods (Table 4). The additional errors of the multi-task model compared with MC dropout were mostly false positives (Table 5), which in screening are less costly than missed lesions.

### 3.5 Results Across Cohorts

Table 6 reports results for each cohort, and Figure 2 shows referral within each cohort.

**Table 6.** Results by cohort for the three uncertainty methods and the multi-task model.

| Cohort | Method | Accuracy (%) | Sensitivity (%) | Specificity (%) | ECE ↓ | AUROC-UQ ↑ |
|---|---|---|---|---|---|---|
| Talwar et al.<br>(*n* = 342) | MC Dropout | 81.58 | 80.12 | 83.04 | 0.1015 | 0.7838 |
|  | Deep Ensembles | 82.75 | 87.72 | 77.78 | 0.0878 | 0.7611 |
|  | Heteroscedastic | 82.75 | 82.46 | 83.04 | 0.1193 | 0.7470 |
|  | Multi-Task | 80.41 | 82.46 | 78.36 | 0.0501 | 0.8138 |
| Grace Camp<br>(*n* = 170) | MC Dropout | 82.94 | 90.80 | 74.70 | 0.1016 | 0.6879 |
|  | Deep Ensembles | 81.18 | 83.91 | 78.31 | 0.0775 | 0.7815 |
|  | Heteroscedastic | 78.24 | 81.61 | 74.70 | 0.1583 | 0.7766 |
|  | Multi-Task | 78.24 | 82.76 | 73.49 | 0.0656 | 0.7966 |
| Desai et al.<br>(*n* = 78) | MC Dropout | 82.05 | 82.50 | 81.58 | 0.1130 | 0.8281 |
|  | Deep Ensembles | 88.46 | 90.00 | 86.84 | 0.0645 | 0.8519 |
|  | Heteroscedastic | 88.46 | 87.50 | 89.47 | 0.1101 | 0.8374 |
|  | Multi-Task | 84.62 | 85.00 | 84.21 | 0.0902 | 0.8359 |
| Vishnu Dental<br>(*n* = 46) | MC Dropout | 67.39 | 65.22 | 69.57 | 0.2134 | 0.6065 |
|  | Deep Ensembles | 71.74 | 69.57 | 73.91 | 0.2269 | 0.5921 |
|  | Heteroscedastic | 71.74 | 65.22 | 78.26 | 0.2288 | 0.4359 |
|  | Multi-Task | 67.39 | 65.22 | 69.57 | 0.2017 | 0.6409 |

Differences between cohorts were larger than differences between models within a cohort. Every model performed worst on the Vishnu Dental cohort, and every model’s uncertainty identified its errors best on Desai et al. This suggests that how difficult a cohort is depends mainly on its images rather than on the uncertainty method. Vishnu Dental contributed the fewest training images, so its images are likely to differ more from the training distribution than those of the other cohorts, and none of the uncertainty quantification methods compensated for this. Referral based on uncertainty should therefore not be relied on for image sources that are poorly represented in training, and a new screening site should validate its referral threshold locally.

For sites similar to the training data, a single referral policy could therefore be applied across screening camps. On Vishnu Dental, the curves lie well above those of the other cohorts and the models behave differently. Referral still lowers the error rate for MC dropout and the multi-task model, and most for the multi-task model. For deep ensembles the error rate first rises and then falls as coverage is reduced. For the heteroscedastic model (Figure 2c), the error rate on retained cases is higher than on the whole cohort over most of the curve, because several of its most confident predictions are wrong.

## 4 Discussion

### 4.1 Principal Findings

Building on earlier work that established DenseNet201 as a reference classifier for smartphone oral screening images [12,13], we examined whether a smaller network could also indicate which of its predictions should be referred. The three uncertainty methods classified images with similar accuracy, and their uncertainty scores ranked errors to a similar degree. They differed in calibration, in the number of confident errors, and in how many cases had to be referred to reach a given accuracy, and deep ensembles were the strongest on these measures. Separately, providing localization guidance left accuracy unchanged but improved its calibration and error detection, and reduced its confident errors more than any of the uncertainty methods.

### 4.2 Choosing an Uncertainty Method

Deep ensembles calibrated their probabilities best and allowed the most cases to be retained at a given accuracy, which agrees with comparisons in other domains [19]. Their cost is that five networks must be trained, stored, and run. On a phone without a network connection this multiplies memory use and inference time by five, which is the constraint that led Desai et al. [13] to propose a smaller model for offline use. MC dropout needs one set of weights, and since dropout is applied only after the backbone, its 30 passes add little to the cost of a single prediction.

The heteroscedastic model separated the classes about as well as the ensemble but was the least calibrated and made the most confident errors. Its variance head learns which training images are noisy, but it does not model epistemic uncertainty, so its variance need not increase for images that differ from the training data [20]. This is consistent with its behavior on Vishnu Dental, where several of its most confident predictions were wrong.

### 4.3 Localization Supervision and Uncertainty

Localization supervision changed the uncertainty estimates without changing accuracy. One possible explanation is that training the network to locate the lesion reduces its reliance on other features of the image, such as lighting, framing, or background. If predictions depend more on the lesion, ambiguous lesions are more likely to receive probabilities near 0.5 and to vary across dropout passes, which would lower ECE and raise AUROC-UQ.

The cost of this approach falls on annotation rather than inference. A clinician must draw a box around each suspicious lesion in the training set, but at test time the localization head can be removed, leaving the same network as the MC dropout model. Because localization supervision brought a single network’s calibration and error detection to a level not significantly different from the ensemble, it may be a practical alternative to ensembling for resource-constrained edge devices.

### 4.4 Conclusions

For smartphone-based oral cancer screening, a compact network can provide uncertainty estimates that identify a useful share of its errors, but the choice of method matters for calibration and for how many patients need to be referred. Deep ensembles performed best among the uncertainty methods when their cost is acceptable. Supervising the network to localize lesions improved the uncertainty estimates of a single network without reducing accuracy, at the cost of bounding box annotation during training. Uncertainty-based referral was not reliable for the image source least represented in training, so referral thresholds should be validated at each new site. Future work should evaluate on sites held out from training, measure performance on devices, and test whether weaker forms of localization supervision give similar benefits with less annotation.

## Funding

This work was supported by iHUB-Data, International Institute of Information Technology, Hyderabad, India. The funding body had no role in the study design and analysis.

## Conflicts of Interest

The authors declare no conflict of interest.

## Data Availability

The datasets analyzed during the current study are not publicly available due to institutional requirements governing data privacy and participant confidentiality. The code used in this study will be made publicly available.

## Notes

### Competing Interest Statement

The authors have declared no competing interest.

